# Predicting human hippocampal microstructure by frequency-dependent multidimensional MRI

**DOI:** 10.64898/2026.12.15.26369823

**Authors:** Omar Narvaez, Jenni Kyyriäinen, Maxime Yon, Sara Gröhn, Tuomas Rauramaa, Arto Immonen, Kuopio Epilepsy Center Epilepsy Surgery Group, Olli Gröhn, Tarja Malm, Reetta Kälviäinen, Jussi Tohka, Alejandra Sierra

## Abstract

A central challenge in neuroimaging is linking magnetic resonance imaging (MRI) measurements to the underlying microstructural changes that drives neurological diseases. Here, we investigated whether frequency-dependent multidimensional diffusion–relaxation correlation MRI (*ω*MDR-MRI) can predict histopathological features of the human hippocampus in mesial temporal lobe epilepsy with hippocampal sclerosis (MTLE-HS), a disorder characterized by neuronal loss, gliosis and microstructural reorganization that are incompletely captured by conventional MRI. *Ex vivo ω*MDR-MRI was performed on resected hippocampi from individuals with and without hippocampal sclerosis. Quantitative histological features describing cellular morphology and tissue organization were extracted from whole slide images (WSI) and used to train random forest regression models relating MRI-derived features to underlying histopathology. Multiple MRI feature representations, including conventional MRI measures and *ω*MDR-derived multidimensional parameters, were evaluated using leave-one-subject-out cross-validation.

Frequency-dependent diffusion information included within *ω*MDR framework provided an improvement in the predictive performance, with cell area emerging as the most accurately predicted histological feature, whereas cell density was more challenging to predict. Predicted maps captured spatial patterns of hippocampal microstructure and revealed marked heterogeneity across hippocampal subfields and along the rostrocaudal axis. Three-dimensional reconstructions of histological predicted parameters demonstrated distinct microstructural differences between non-sclerotic and sclerotic hippocampi that extended beyond information obtainable from individual histological sections.

These findings demonstrate that *ω*MDR-MRI encodes biologically meaningful information related to cellular morphology and tissue organization in the human hippocampus. By enabling prediction of histopathological features from MRI measurements, *ω*MDR-MRI represents a step towards non-invasive histology and provides a framework for improving the characterization of epilepsy-associated pathology. More broadly, this approach may facilitate the development of quantitative imaging biomarkers linked directly to tissue microstructure across a range of neurological diseases.

## Introduction

Diseases, disorders, and injuries of the brain are among the leading causes of disability and mortality worldwide, yet the cellular and microstructural alterations that drive these conditions often remain inaccessible to non-invasive assessment. Consequently, a longstanding goal of magnetic resonance imaging (MRI) has been the development of a form of “non-invasive histology” capable of inferring tissue architecture and pathology directly from MRI. This challenge is particularly evident in epilepsy, a disorder affecting more than 50 million people globally. Approximately one-third of all patients with epilepsy develop drug-resistant epilepsy and may benefit from surgical treatment, yet current diagnostic imaging remains imperfect.^1^ For example, mesial temporal lobe epilepsy with hippocampal sclerosis (MTLE-HS) is typically inferred from macroscopic imaging features such as hippocampal atrophy, increased T2-weighted signal, and disruption of internal hippocampal architecture. However, these markers incompletely reflect the underlying cytoarchitectural alterations, and between 5 to 10% of patients with histologically confirmed HS remain MRI negative.^2^ On the other hand, histopathology reveal a complex spectrum of pathological alterations involving neuronal loss, gliosis, network reorganization, inflammation and microstructural remodeling of mesial temporal structures.^3–5^ More broadly, this radiological–histopathological dissociation highlights a fundamental limitation of current neuroimaging: while MRI sensitively detects mesoscopic structural abnormalities, its ability to characterize the underlying cellular architecture and tissue composition remains limited, leaving histopathology as the diagnostic gold standard.

MRI has undergone substantial technological development over the past decades. Advances in pulse sequence design, multi-channel receiver coils, and ultra-high-field systems (7 T) have led to marked improvements in spatial resolution, signal-to-noise ratio, and tissue contrast. ^6–8^ Despite these advances, the spatial resolution of MRI has remained largely unchanged on the order of ∼0.7-3 mm in clinical settings. At this scale, image contrast reflects an ensemble average over large number of cellular structures, providing only indirect access to the cellular composition and microstructural heterogeneity that drive many neurological diseases. Consequently, critical pathological processes may remain undetected or only partially characterized despite their central role in disease progression and treatment response.

Recent advances in diffusion MRI have included the development of frequency-dependent multidimensional diffusion–relaxation correlation MRI (*ω*MDR-MRI), which overcomes some of these limitations by disentangling distinct microstructural environments within a voxel based on their coupled diffusion and relaxation characteristics.^9–11^ *ω*MDR-MRI integrates frequency-dependent *b*-tensor–encoded diffusion with relaxation measurements to provide a substantially more detailed and comprehensive characterization of tissue microstructure.^12,13^ This approach leverages gradient waveforms and varies concomitantly acquisition parameters, including b-value (trace), normalized anisotropy (b_Δ_), gradient orientation (Θ, Φ), centroid frequency (*ω*_cent_), repetition time (τR), and echo time (τE), to interrogate microstructural organization across multiple contrast dimensions. *ω*MDR-MRI enables per-voxel estimation of rich, nonparametric distributions (**D**(*ω*)–*R*_1_–*R*_2_ distributions) capturing diffusivity, anisotropy, relaxation properties. Given the increased microstructural sensitivity of *ω*MDR-MRI, a crucial next step is to determine whether this method can bridge the longstanding gap between MRI, and cellular-level information derived from histopathology. While *ω*MDR-MRI raises the prospect of inferring tissue architecture non-invasively, establishing biologically meaningful interpretations of these multidimensional signatures requires quantitative histopathological reference standards.

The progressive digitalization of histopathology has transformed diagnostic workflows and created new opportunities for systematic MRI–histology comparisons at an unprecedented scale. However, extracting structured and quantitative descriptions of tissue architecture from whole-slide imaging (WSI) remains a major challenge. Recent advances in foundation models for cell segmentation, such as the Segment Anything Model (SAM), provide a powerful framework for automated histological segmentation.^14^ These approaches enable scalable delineation of cellular and tissue components across large images, transforming WSI into quantitative representations of morphology, quantitative metrics, and spatial organization. When combined with machine-learning approaches, these measurements provide high-dimensional and interpretable descriptions of tissue architecture and disease-associated remodeling. In this context, random forest (RF) regression offers a flexible framework for modelling relationships between MRI-derived measurements and quantitative histological descriptors.^12,15^ By capturing complex, non-linear associations between heterogeneous features without requiring explicit assumptions about data distributions, RF models enable the identification of imaging signatures associated with specific microstructural alterations and facilitate prediction of histopathological characteristics from MRI data.

Here, we systematically evaluate whether *ω*MDR-MRI-derived measures can be used as predictors of cellular-scale histopathological features of the human hippocampus in drug-resistant MTLE-HS. Using high-resolution *ex vivo* MRI of hippocampal specimens from individuals with and without HS, we trained and applied voxel-wise RF regression models to examine whether multidimensional diffusion–relaxation signatures can quantitatively predict underlying histopathological architecture beyond conventional MRI. We tested whether *ω*MDR-MRI signatures predict key histopathological features, including neuronal loss, gliosis, and cytoarchitectural reorganization, and whether they distinguish HS from non-sclerotic tissue. In addition, we assess the extension of these predictions in the whole specimen in three dimensions (3D). Collectively, this work evaluates *ω*MDR-MRI as a quantitative imaging framework capable of inferring histopathological hallmarks from *ex vivo* MRI. This framework has the potential for *in vivo* translation to improve detection of disease-relevant hippocampal microstructure and support more accurate, individualized diagnosis, treatment and surgical planning in patients with drug-resistant MTLE-HS.

## Materials and methods

### Participants

Six patients with drug-resistant focal epilepsy underwent anterior temporal lobectomy (**Table 1**). Patients with no-HS were diagnosed either with low grade, long-term epilepsy associated tumor (LEAT) or focal cortical dysplasia (FCD) ILAE type 1A by a neuropathologist based on histology. The remaining four patients were diagnosed with with HS ILAE type 1 or HS ILAE type 2.^16^ Patients were recruited after detailed multidisciplinary preoperative evaluation and recommendation of epilepsy surgery at the Epilepsy Center at Kuopio University Hospital (KUH).^17^ The Ethics Committee of KUH has approved the study for patients in 2015 (128/2015, 21.4.2015). The tenets of the Declaration of Helsinki are followed. We have also updated the consents and patient information in 2018-2019 according to the European Union General Data Protection Regulation. Each patient or a legal guardian provided written informed consent to study procedures before any procedure was performed. Patient information was pseudonymized, and only the patient code was used for identification.

**Table 1:** Demographic and clinical characteristics of the patients.

| **Cases** | **Sex** | **Age at onset (years)** | **Age at surgery (years)** | **Diagnosis based on MRI** | **Hemisphere** | **HS ILAE type based on histology** |
|---|---|---|---|---|---|---|
| 1 | M | 20-24 | 45-49 | no-HS | Left | No sclerosis |
| 2 | F | 25-29 | 35-39 | no-HS | Right | No sclerosis |
| 3 | M | 0-4 | 10-14 | HS | Right | HS ILAE 1 |
| 4 | F | 5-9 | 25-29 | HS | Left | HS ILAE 1 |
| 5 | M | 10-14 | 30-34 | HS | Left | HS ILAE 2 |
| 6 | F | 0-4 | 40-44 | HS | Left | HS ILAE 2 |

### Sample resection and *ex vivo* MRI at 11.7 T

Kyyriäinen *et al.* describes the data collection workflow of the hippocampal samples included in this study.^18^ Briefly, during surgery, the epileptogenic zone was resected from each patient, and the excised tissue was immediately placed in ice-cold artificial cerebrospinal fluid saturated with oxygen. A neuropathologist sectioned the tissue in the coronal plane to allocate tissue slabs for standard diagnostic procedures and research purposes. Although the samples include intact hippocampal formation, we refer them as hippocampus as the current classification of hippocampal sclerosis in temporal lobe epilepsy only contains parts of hippocampus proper.^16^ Each intermediate hippocampal slabs assigned for *ex vivo* MRI was approximately 1 x 1.5 cm^2^ in size. The samples were immediately fixed with 4% paraformaldehyde (PFA) in 0.1M phosphate buffer (PB) for a minimum of four days and stored in 2% PFA until imaging. After imaging, the entire specimens were sectioned for histology.

The specimens were immersed in 0.1M phosphate buffer saline one day before scanning and subsequently placed in a 10-mm NMR tube containing a perfluorinated compound (Galden, Solvay, Italy) to suppress the surrounding signal. *Ex vivo* MRI was performed in an 11.7-T vertical Bruker scanner with maximum gradient strength of 3,000 mT/m and using a 10-mm coil. The *ω*MDR images were obtained using a segmented Spin Echo-Echo Planar Imaging sequence modified to acquire diffusion with general gradient waveforms^19–21^. The acquisition consisted of two repetitions to include reversed phase-encode images for later susceptibility artefact correction. The multidimensional acquisition consisted of 352 images with a voxel size of 0.125 × 0.148 × 0.148 mm^3^ varying b-value (0.436-9.21·10^9^ sm^−2^), 10-90% centroid frequency *ω*_cent_/2*π* (32-252 Hz), normalized anisotropy b_Δ_ (–0.5, 0, 0.5, and 1), orientation (Θ, Φ), repetition time *τ*R (800-3,500 ms), and echo time *τ*E (11-65 ms) in a total scanning time of 22 hours per sample.

### Nonparametric D(*ω*)-R1-R2-distributions and their visualization

In this study, the multidimensional space was resolved by estimating the nonparametric **D**(*ω*)-*R*_1_-*R*_2_-distributions^10^, as follows:

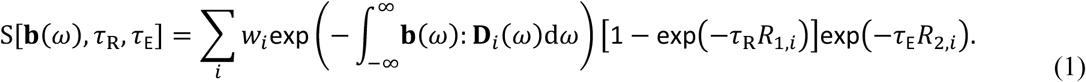

From the inversion of **Eq. 1** and using the Lorentzian approximation, each component in the **D**(*ω*)-*R*_1_-*R*_2_-distributions is defined by a weight *w* and parameter set [*D*_‖_, *D*_⟘_, *θ*, *ϕ*, *D*_0_, Γ_‖_, Γ_⟘_, *R*_1_, *R*_2_]. We used the Monte Carlo inversion method^10,11,22^ to compute the ensemble of solutions using Matlab (Natick, Massachusetts: The MathWorks Inc.) with the *md-dmri* toolbox.^23^

The Monte Carlo inversion was configured with 20 proliferation steps and 20 mutation/extinction steps using 200 input components per step and 10 output components. Bootstrapping was performed with 100 repetitions based on random sampling with replacement. Each solution contained the component. **D**(*ω*) distributions were evaluated at selected frequencies within the 10th and 90th percentiles of the *ω* range encoded by the gradient waveforms ^24^, giving *ω*-dependent distributions [*D*_‖_(*ω*), *D*_⟘_(*ω*), *θ*, *ϕ*, *R*_1_, *R*_2_].

The metrics derived from the **D**(*ω*)-*R*_1_-*R*_2_-distributions include isotropic diffusivity *D*_iso_(*ω*), squared normalized anisotropy *D*_Δ_^2^(*ω*) through:

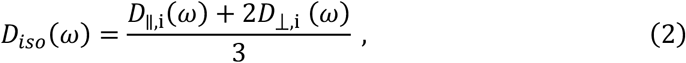

and

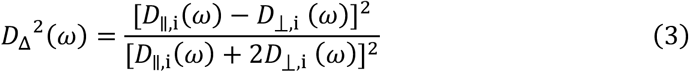

respectively.

In line with previous frequency-dependent multidimensional studies,^9,10,21,25,26^ the effect in *ω*-dependent *D*_iso_ and *D*_Δ_^2^ is obtained using the difference within the low and high *ω* window.

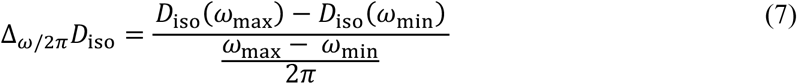

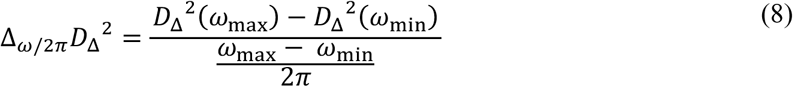

In this work, the per-voxel distributions are visualized as bin-resolved signal fractions *f*_bin*n*_, means E_bin*n*_ [*X*], variances V_bin*n*_ [*X*], and covariances C_bin*n*_ [*X,Y*] to compute parameter maps.^27^ We used the per-voxel *f*_bin*n*_ and E_bin*n*_ [*X*] encoded as brightness and color, respectively for visualization, and calculated as follows:

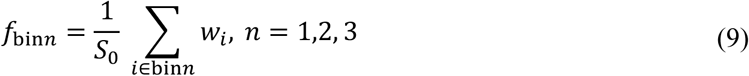

and

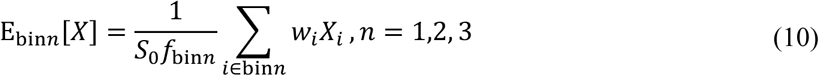

Diffusion tensor imaging metrics, fractional anisotropy (FA) and mean diffusivity (MD), were calculated from the multidimensional data.^28^

### Tissue processing and histology

Following *ex vivo* MRI, all the samples were cryoprotected in 30% sucrose prepared in 0.1M PB, snap-frozen in liquid nitrogen, and preserved at –70 °C until sectioning. Samples were sectioned in coronal plane into 20-µm thick sections using a cryostat (Leica CM1950, IL, USA), collected consecutively to enable a systematic histopathological assessment, and stored in at –20 °C until further processing.

Every sixth section (1:6) was stained with Nissl (thionin) to evaluate overall cytoarchitecture. Whole sections photomicrographs were acquired as high-resolution images of the entire tissue at 40x magnification leading to 0.1369 μm^2^ pixel resolution, using a VS200 research slide scanner (Olympus, Evident Corporation, Shinjuku, Tokyo, Japan).

The photomicrographs were analyzed using a fine-tuned version of the vision transformer-based SAM,^29^ which enabled improved automated segmentation of cell bodies. First, fine tuning was carried out using 20 Nissl staining tiles of 1000 px^2^ at the native photomicrograph resolution of 0.1369 μm^2^ and 4 tiles for validation. The tiles were segmented semiautomatically using a large pre-trained vision transformer (ViT-L) SAM (microSAM, v. 1.0.1)^14^ and edited manually in Napari^30^ (Napari, v. 0.4.19). However, to accelerate cell segmentation, we downsampled the photomicrographs to a pixel size of 0.5476 μm^2^ which required a second fine tuning pass. This time using 10 Nissl staining tiles 1000 px^2^ with a pixel size of 0.5476 μm^2^ and 2 for validation. This final model was used to produce the segmentation of the hippocampi WSI. Two photomicrographs per sample were selected to achieve spatial correspondence with a selected MRI slice. From each segmented photomicrograph, we extracted morphological measurements, including cell area, length, maximum and minimum diameter, circularity, and solidity to quantitatively characterize the cytoarchitecture in the whole Nissl-stained sections.

### Non-linear regression and cross validation analyses

The segmented photomicrographs were downsampled to a pixel size of 150 μm^2^ to create histology-derived quantitative maps for each of the morphological measurements, including cell area, length, maximum and minimum diameter, circularity, solidity and density (**Fig. 1A**). For each case, the paired cell density maps were aligned, averaged and registered to their corresponding MRI slice using ANTs software^31^ using mutual information for linear transformations and cross correlation for non-linear transformations (**Fig. 1B**), then the resulted transformation matrix was applied to the rest of histology-derived quantitative maps. This process was repeated for a consecutive MRI slice, leading to a total of twelve averaged histological section with its corresponding twelve MRI slices for all the six specimens.

**Figure 1.**
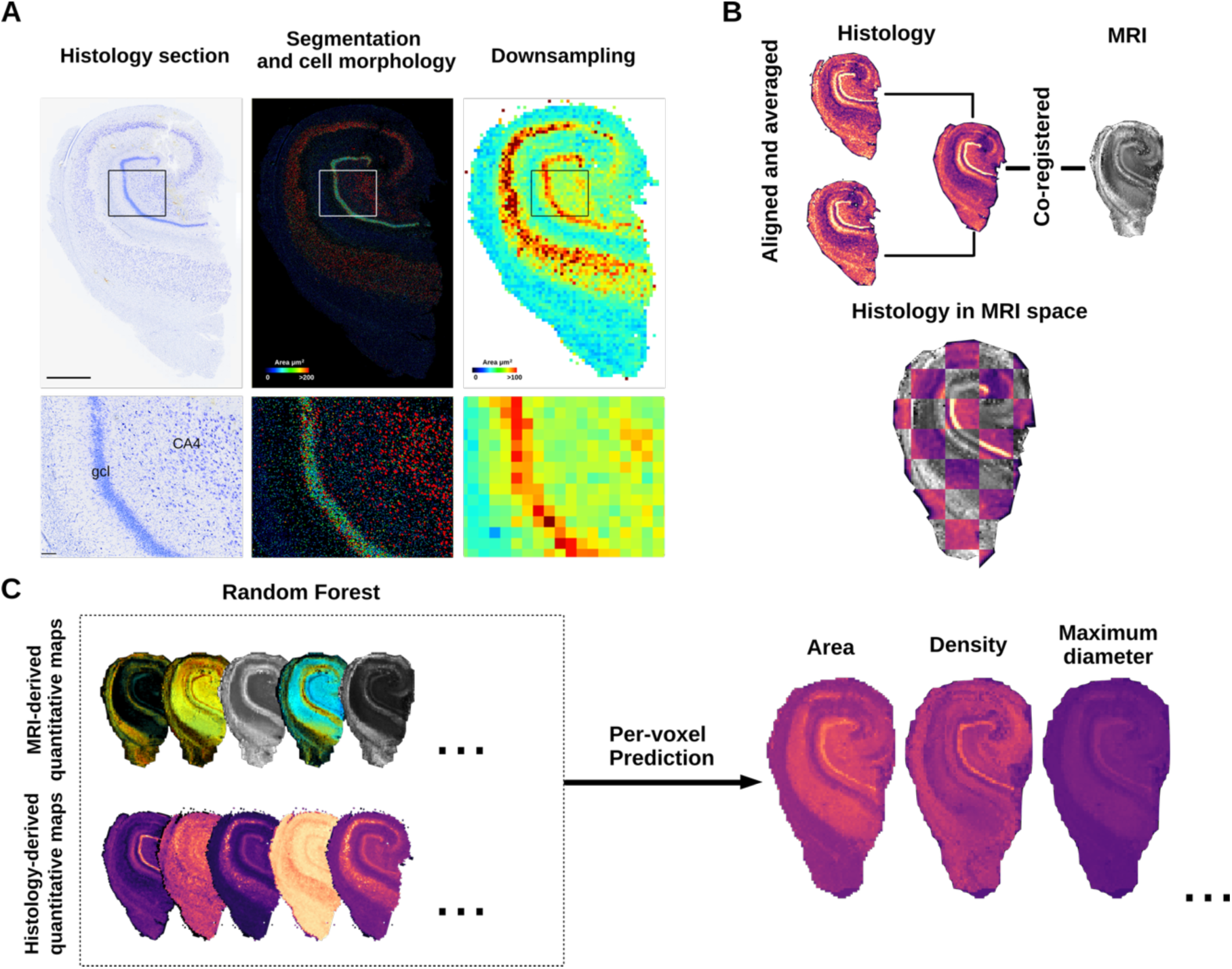
(**A**) Representative Nissl-stained section from a non-sclerotic hippocampus (scale bar: 2 mm), showing corresponding cell segmentation and downsampled maps along with higher-magnification views of the granule cell layer and CA4 regions (scale bar: 200 μm). (**B**) Alignment and averaging of histology-derived quantitative maps followed by co-registration with MRI. (**C**) Random forest (RF) regression framework integrating MRI-derived parameters with cell morphology maps to generate per-voxel predictions.

A voxel-wise RF regression^32^ framework (TreeBagger, Natick, Massachusetts: MATLAB 2024b, The MathWorks Inc.) as described in^12^ was used to model the relationship between MRI-derived measures (predictors) and quantitative histological features (targets). RF relies on ensemble learning, aggregating multiple predictions from individual trees, therefore generally reducing susceptibility to overfitting and improving robustness, allowing the modelling of complex non-linear relationships. This robustness also influenced our decision to use RF over multilayer perceptron, whose performance can vary over datasets depending on hyperparameter choices e.g. layer size. Consequently, the voxel-wise RF regression framework enabled the quantitative prediction of tissue microstructural properties based on MRI. In this study, we used 500 trees in each model with a leaf size of 50 and numPredictorstoSample was set to default (one third of the number of variables). This relatively large leaf size was due to the voxel-wise nature of the prediction, to reduce computation time with shallower trees without notable loss of performance. The number of trees and numPredictorstoSample were determined from hyperparameter tuning with out-of-bag (OOB) error and coefficient of determination (R²), while the rest of the parameters were kept at default values. The R² for the explanatory model trained on all data quantifies the proportion of variance in the target explained by the model i.e. “goodness of fit”. Ten separate RF explanatory models were trained and evaluated using different sets of MRI-derived features: conventional MRI (2 maps), *ω*MDR per-voxel means (6 maps), *ω*MDR bin-resolved (18 maps), ωMDR means and bin-resolved (24 maps), *ω*MDR distribution correlation matrices (120 maps), raw 352 (352 images), raw 26 data (26 images), *ω*MDR gray matter cluster-resolved (12 maps), *ω*MDR restriction cluster-resolved (6 maps), and “fusion” model combining 184 maps and images (**Supplementary Table 1**).

Predictive model performance was evaluated using leave-one-subject-out cross-validation (LOSO-CV). For each LOSO-CV iteration, all voxels from one held-out subject were reserved as the test-set, while the predictors from the remaining subjects were used to train the RF model. The trained model was subsequently applied to the held-out subject, and the predicted values were compared with the corresponding observed histological measurements. The predictive performance was quantified using the mean E[*X*] and variance V[*X*] of model generalization (Q²), mean absolute error (MAE), mean squared error (MSE), and correlation coefficient R.

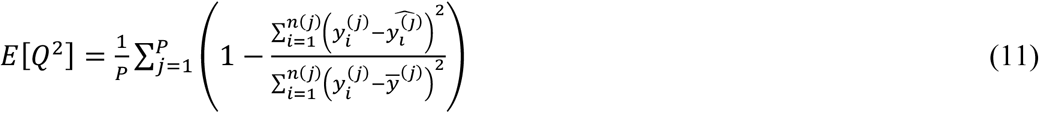

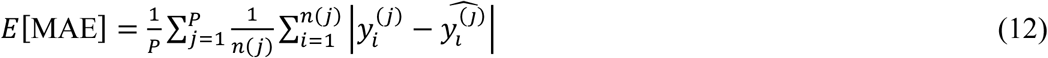

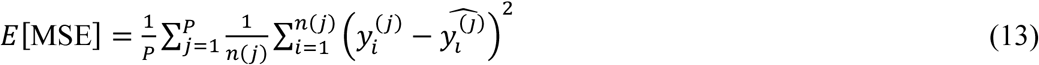

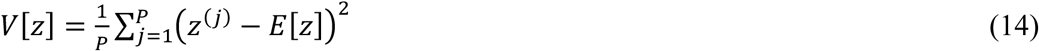

where P is number of subjects, *y_i_*^(*j*)^ is the true target value for sample j at voxel i, ȳ^(j)^ is the average of true target values and 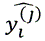 is the predicted target value. Q² quantifies how well the model predicts target values in previously unseen data relative to predicting their mean, i.e. the average target value ignoring MRI^33^. MAE and MSE were included to quantify the magnitude of prediction error, and the correlation coefficient R was used to quantify the correspondence between the predicted and observed values. R and Q² provide complementary information, as R is insensitive to systematic bias such as consistent over- or underestimation. LOSO-CV was repeated until each subject had served as a test set, providing an estimate of out-of-sample predictive performance and model generalizability across independent samples.

Regions of interest (ROIs) were manually delineated within the granule cell layer for all cases using E[*D*_Δ_^2^] and E[Δ*_ω_*_/2*π*_*D*_iso_] maps as guide. Quantitative measurements derived from histology, including cell area and cell density, were compared with the corresponding predictions obtained from the LOSO-CV framework.

### Predictive models in 3D

To evaluate extension beyond the training regions, the RF model with the highest Q² value was subsequently applied to all MRI slices to generate 3D reconstructions of predicted histological features. As model training was restricted to local 2D MRI-histology correspondences, whole-volume application of the trained model allowed the evaluation of generalizability of the learned MRI-histology relationships to previously unseen regions of the hippocampus.

Following the volumetric 3D prediction, the granule cell layer was segmented throughout the entire volume for each case. Because the geometry and extent of the granule cell layer varied across specimens, a 3D skeleton was computed from each segmentation to define a centerline representation of the structure. Mean predicted values were then sampled along this centerline on a slice-by-slice basis. To enable comparisons across subjects with differing granule cell layer lengths, each position along the centerline was normalized to a range between 0 and 1. The normalized path length within each slice was subsequently divided into 15 equally spaced bins, and the corresponding mean values were visualized as heatmaps to characterize spatial variations in predicted histological features along the granule cell layer.

### Data availability

The data that support the findings of this study are not openly available due to reasons of sensitivity. Pseudonymized data may be available from University of Eastern Finland and Kuopio University Hospital, Wellbeing Services County of North Savo for qualified academic investigators after signing a material transfer agreement. Data will be shared for the sole purpose of replicating procedures and results. Segmentation and processing code is available on Github: https://github.com/UEF-Multiscale-Imaging.

## Results

### Histological assessment of HS

Our study includes two cases who were diagnosed with no-HS, two with HS ILAE type 1 and two with HS ILAE type 2. Visual qualitative analysis of surgically resected samples of two no-HS cases revealed no apparent neuronal cell loss in any of the hippocampal subfields (**Fig. 2A, B, G and J**). In no-HS case 1, the granular cell layer appeared dense and well-organized (**Fig. 2J**), whereas no-HS case 2 showed granule cell dispersion and partial thinning. The CA1 subfield and subiculum contained occasional pyknotic neurons. HS ILAE type 1 cases exhibited pronounced pyramidal cell loss in both CA1 and CA4 subfields (**Fig. 2H and K**). In HS ILAE type 1 case 3, the granular cell layer exhibited dispersion with bi-laminar pattern (**Fig. 2K**). In the CA1 subfield, almost complete loss of neurons was accompanied by gliosis particularly in proximal CA1 extending to CA4 subfield (**Fig. 2H and K**). In HS ILAE type 1 case 4, the granular cell layer appeared dispersed and thinned. In the CA1 subfield, the complete loss of neurons was accompanied by gliosis. HS ILAE type 2 cases presented CA1 predominant pyramidal cell loss and gliosis (**Fig. 2I**). In HS ILAE type 2 case 5, the granular cell layer was thinned, and no apparent neuronal cell loss is seen in the CA4 subfield (**Fig. 2L**). In HS ILAE type 2 case 6, the granular cell layer was dispersed, thinned, and clusters of granular cells were present in the molecular layer.

**Figure 2.**
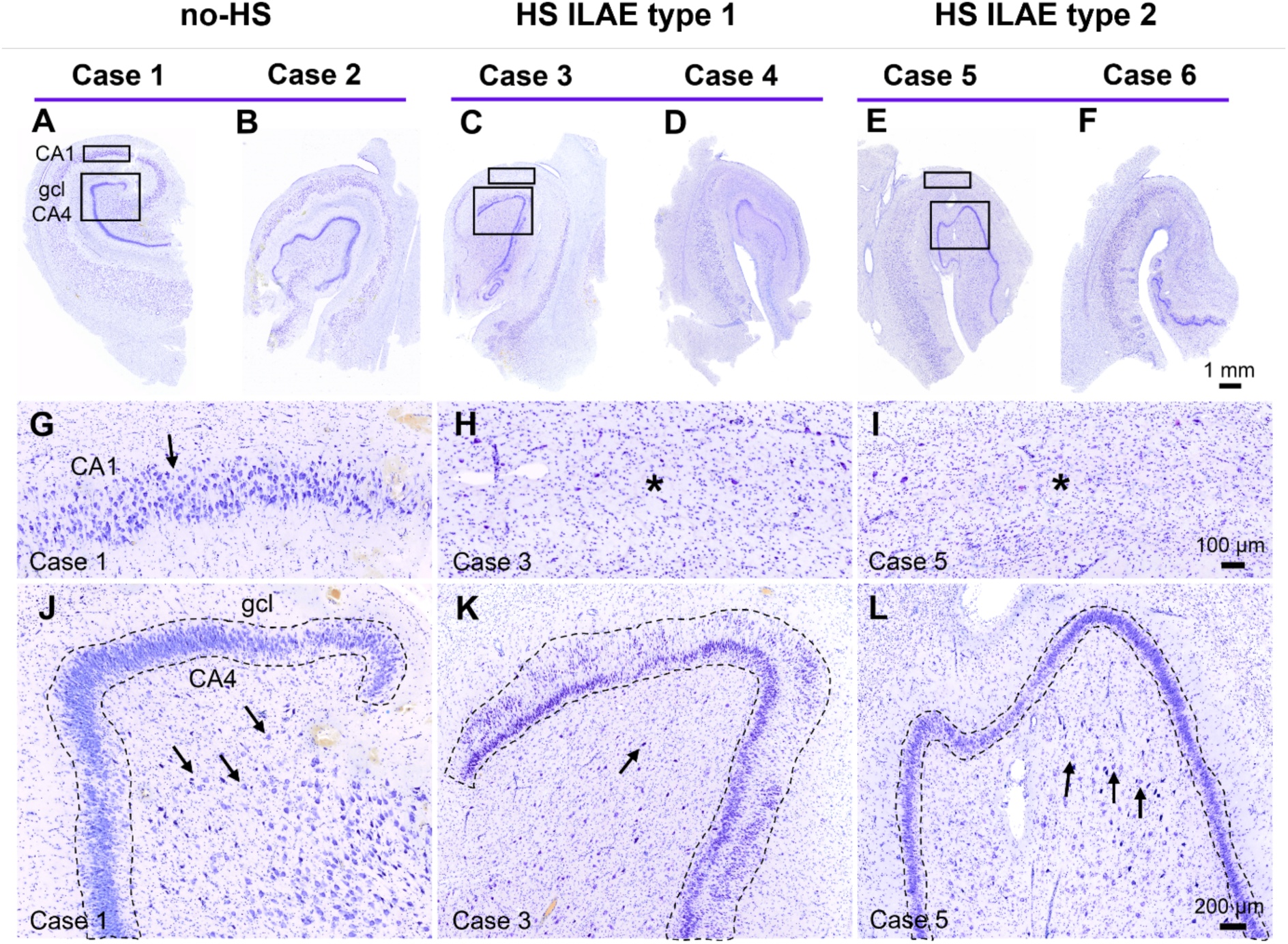
Representative photomicrographs of the Nissl-stained sections of cases with and without hippocampal sclerosis. (**A-F**) Overview of the MRI-matched sections of all six cases classified into three categories; no hippocampal sclerosis (no-HS), HS ILAE type 1 and HS ILAE type 2. Boxes in panel A, C and E indicate the areas chosen for panels G-L. (**G-I**) Higher magnification photomicrographs of selected cases showing the intact CA1 pyramidal cell layer in no-HS and pyramidal cell loss and gliosis in HS ILAE type 1 and 2 cases. Arrow in panel G indicates pyramidal cells layer in the no-HS case, whereas in panels H and I, the asterisk marks the lack neuronal cell and presence of gliosis. (**J-L**) Higher magnification photomicrographs of the granular cell layer and CA4 subfield. Dashed outline indicates the granule cell layer, and arrows point to neurons in the CA4 subfield. Abbreviations: Cornu ammonis 1 (CA1), cornu ammonis 4 (CA4), granular cell layer (gcl), international league against epilepsy (ILAE), no hippocampal sclerosis (no-HS).

### Non-linear predictions

During RF model training, we explored the possibility of over or under fitting in our training through hyperparameter optimization. RF hyperparameters were evaluated by examining the model’s R² and out-of-bag (OOB) error. The minimum leaf size was varied to assess the effect of tree complexity on predictive performance. Smaller leaf sizes allow the individual trees to become more complex and can increase the risk of overfitting, whereas larger leaf sizes produce simpler models that may underfit the data. The selected leaf size provided a suitable balance between predictive performance and model complexity. When the model was further evaluated using LOSO-CV, the resulting Q², MSE, R, and MAE values remained relatively stable across the different leaf sizes and numbers of trees, particularly beyond approximately 200 trees. This indicates that the predictive performance of the model was relatively insensitive to these hyperparameter variations once enough trees were included for the ensemble estimate to stabilize.

Model performance varied across histological features but showed consistent patterns across the MRI feature sets. For the explanatory models, the coefficient of determination R^2^ ranged between 0.167 for circularity using conventional MRI data, to 0.742 for cell area prediction using the raw 352 model. For the predictive models evaluated with LOSO-CV, both Q² and R (**Fig. 3**), were highest for area, maximum diameter, minimum diameter, and length. In contrast, predictions of circularity and solidity and density were substantially weaker, yielding lower Q² and R values across all models. The highest predictive performance was achieved for cell area, with the fusion model yielding the largest Q² value (Q² = 0.411), followed closely by the *ω*MDR bin-resolved model (Q² = 0.394). In contrast, the lowest performance was observed for cell density, where the model based on 26 raw images produced a negative Q² value (Q² = −0.112). Although the fusion model demonstrated the best overall performance across the histology-derived metrics, it was also the most computationally demanding, requiring 184 parameter maps and images. Therefore, the *ω*MDR bin-resolved model was considered the optimal compromise between predictive accuracy and computational efficiency, achieving near-best performance while relying on only 18 parameter maps. A detailed table including R^2^ and LOSO-CV metrics across all models is included in supplementary material (**Supplementary Table 2**).

**Figure 3.**
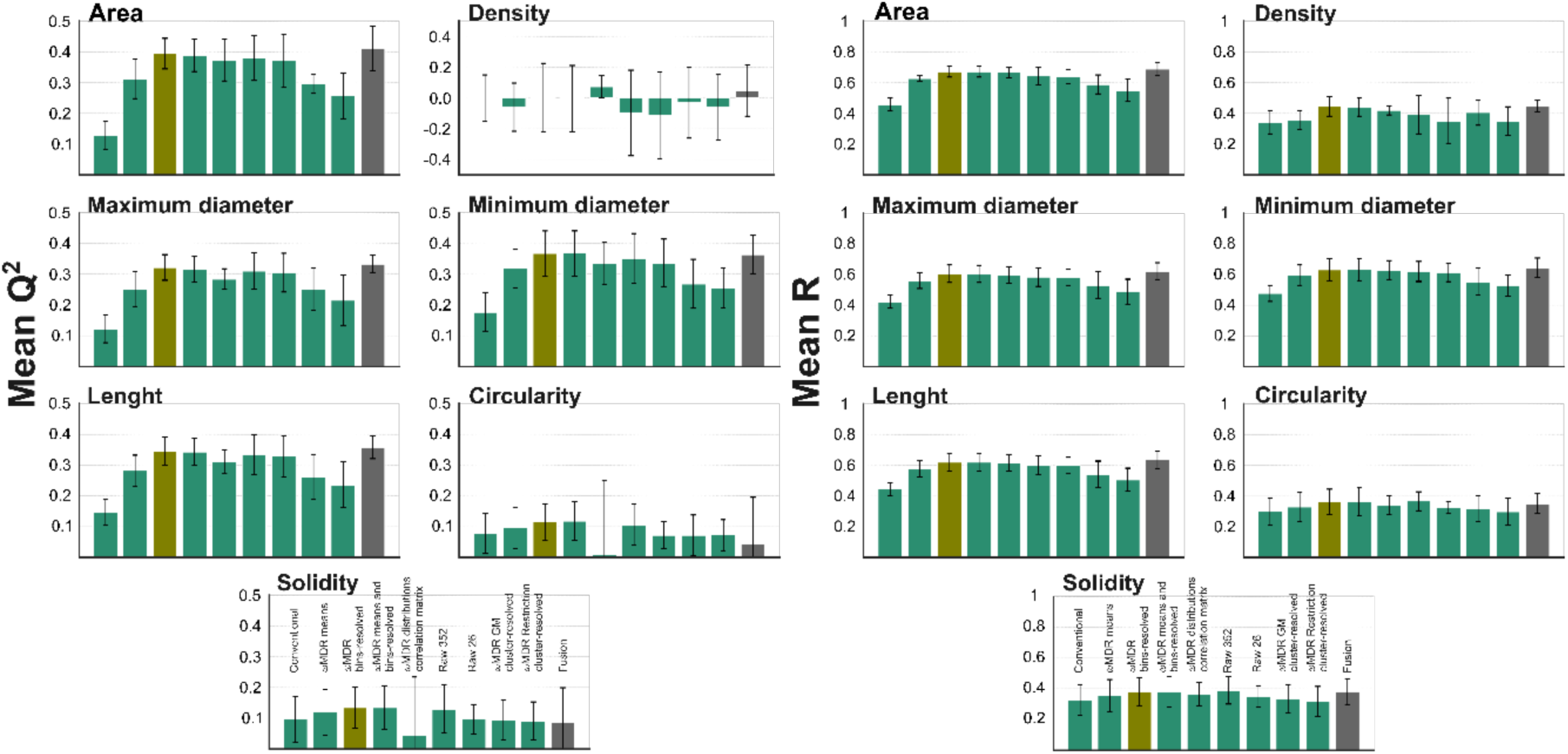
Leave-one-subject-out cross-validation (LOSO-CV) mean Q^2^ and R performance across models and histology-derived metrics. Bar plots show mean (**A**) Q^2^ and (**B**) Mean R values with variance for each model type. Olive and gray colours highlight the results from *ω*MDR bin-resolved and fusion models, respectively.

**Figure 4** presents LOSO-CV prediction maps from a single slice of each subject for cell area and cell density. Five models were selected based on their mean Q² performance across all histology-derived metrics from **Figure 3**. For cell area, visual comparison with the ground-truth histology revealed a general tendency toward underestimation across the hippocampus, particularly in regions characterized by larger cells, including the granule cell layer, CA1, and subiculum (**Fig. 4A**). This effect was most pronounced for the conventional MRI model, which consistently underestimated cell area across specimens. The *ω*MDR bin-resolved model showed improved agreement with the ground truth, although underestimation remained evident, particularly in no-HS cases. The raw 352 model produced higher predicted values in the granule cell layer, CA1, and subiculum of no-HS samples compared with the other models, but additionally overestimated cell area in CA4. In contrast, predictions for HS ILAE type 1 and HS ILAE type 2 specimens were generally more underestimated than those obtained with the *ω*MDR bin-resolved model. The *ω*MDR restriction cluster-resolved model displayed a similar spatial pattern to the raw 352-feature model, but with improved prediction in the CA1 region of no-HS tissue. The fusion model closely resembled the *ω*MDR bin-resolved predictions overall, although more pronounced underestimation was observed in HS ILAE type 1 specimens.

**Figure 4.**
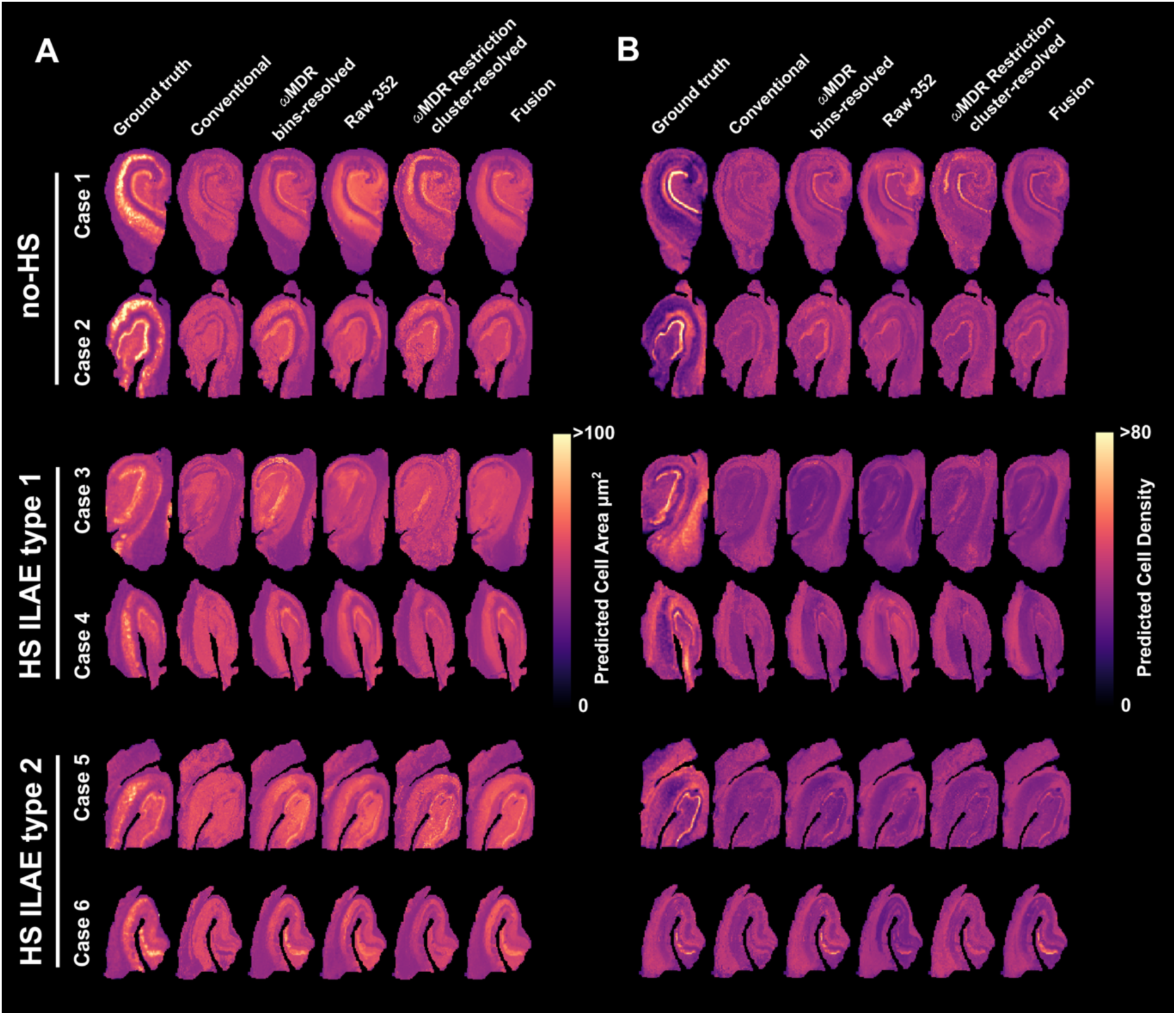
Leave-one-subject-out cross-validation (LOSO-CV) cell area and cell density prediction results from one slice per subject. Ground truth cell area **(A)** and density (**B**) compared with its predictions from five representative models; conventional, *ω*MDR bin-resolved, raw 352, *ω*MDR restriction cluster-resolved and fusion. This comparison is visualized for no-HS, HS ILAE type 1 and 2.

Cell density predictions (**Fig. 4B**) corresponded to the lowest-performing histological metric according to the mean Q² values shown in **Figure 3**. Across all models, cell density was generally overestimated in the subiculum, CA1, and CA4 regions, while being underestimated in the granule cell layer. Consistent with the quantitative analysis, only the *ω*MDR distribution correlation matrix model and the fusion model achieved positive Q² values (**Fig. 3**), although both still displayed substantial regional prediction errors.

### ROI-based analysis

To further evaluate model performance, we performed an ROI analysis within the granule cell layer (**Fig. 5**), focusing on the selected models shown in **Figure 4**. For cell area (**Fig. 5A**), ground-truth values in no-HS tissue were 75 ± 9 µm^2^ and 87 ± 10 µm^2^ for cases 1 and 2, respectively. Corresponding values for HS ILAE type 1 specimens were 73 ± 7 µm^2^ (case 3) and 62 ± 6 µm^2^ (case 4), while HS ILAE type 2 specimens showed values of 69 ± 6 µm^2^ (case 5) and 80 ± 15 µm^2^ (case 6). The conventional model presented the lowest similarity to ground truth in all the cases, meanwhile the *ω*MDR bin-resolved model results showed the closest resemblance in no-HS, 68 ± 5 µm^2^ (case 1) and 66 ± 10 µm^2^ (case 2). HS ILAE type 1 cases resulted in 67 ± 7 µm^2^ (case 3) and in 55 ± 7 µm^2^ (case 4). The values for HS ILAE type 2 cases were 69 ± 6 µm^2^ (case 5) and 70 ± 8 µm^2^ (case 6). These results indicate the poorest performance for cell area prediction for cases 2 and 6, and best for case 5 followed by case 1 and 4.

**Figure 5.**
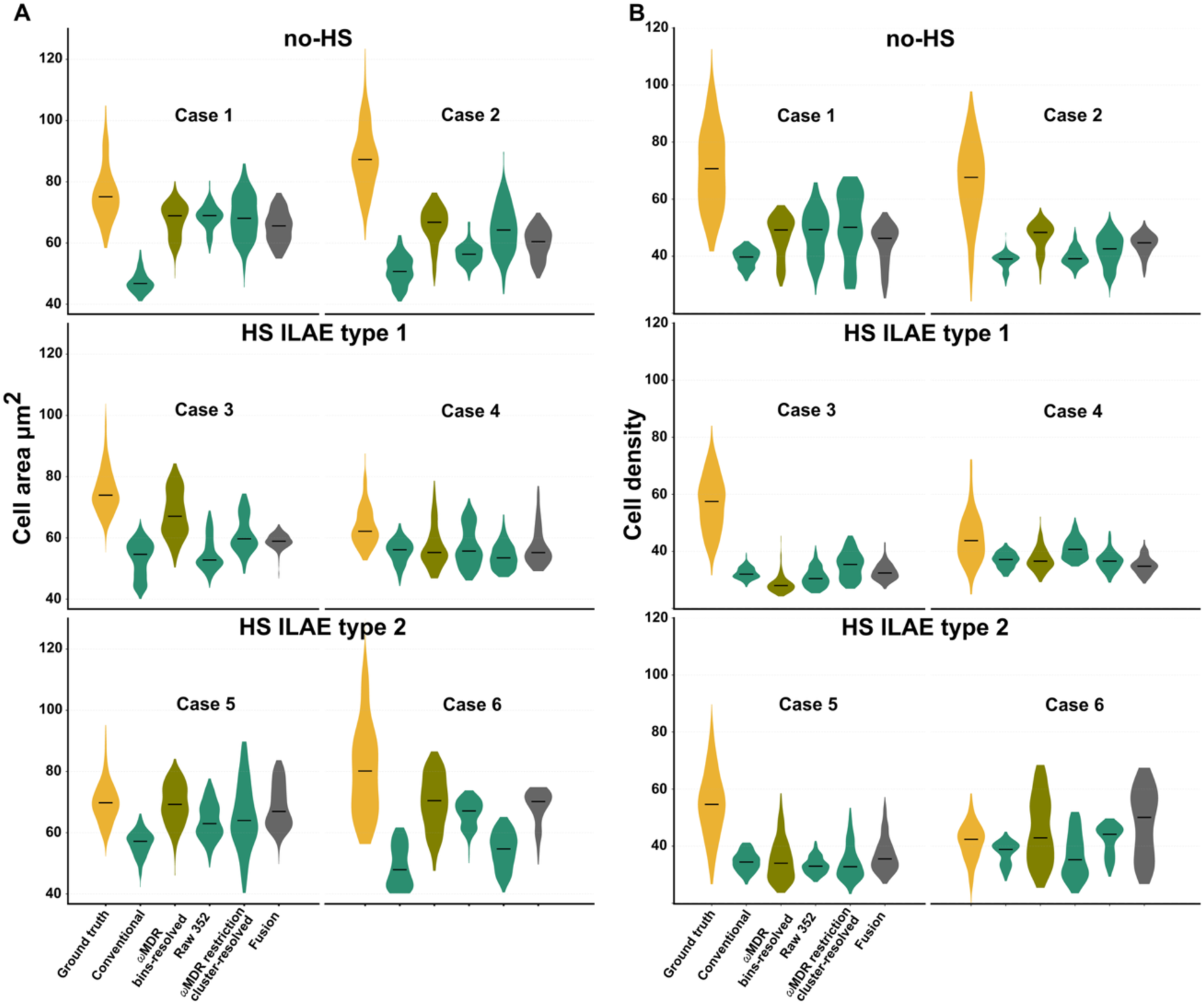
Violin plots for cell area and density in the granule cell layer for the five selected models. **(A)** Cell area quantification of the granule cell layer from ground truth (yellow) and five prediction models, conventional, *ω*MDR bin-resolved (olive), Raw 352, *ω*MDR restriction cluster-resolved, and fusion (gray). The granule cell layer quantification is displayed for all the cases of the non-sclerotic, HS ILAE type, 1 and type 2. **(A)** Cell density quantification of the granule cell layer following the same arrange and colour coding for ground truth and prediction models.

Cell density measurements within the granule cell layer are shown in **Figure 5B**. Ground-truth values for no-HS tissue were 70 ± 14 (case 1) and 67 ± 14 (case 2). Cell density was reduced in HS ILAE type 1 specimens, with values of 57 ± 10 (case 3) and 43 ± 8 (case 4), and similarly decreased in HS ILAE type 2 hippocampi, reaching 54 ± 11 (case 5) and 42 ± 6 (case 6). Consistent with the low Q² values reported for this metric in **Figure 3**, most models underestimated cell density across subjects. The principal exception was HS ILAE type 2 case 6, for which the *ω*MDR bin-resolved, *ω*MDR restriction cluster-resolved and fusion models produced closer density estimates to ground-truth values.

### 3D MRI-based histology predictions

Following the LOSO-CV framework, the *ω*MDR bin-resolved model was subsequently applied to all remaining slices within each volume, enabling whole-volume prediction of histological features. **Figure 6** presents 3D reconstructions of cell area (**Fig. 6A**) and cell density (**Fig. 6B**) for the no-HS, HS ILAE type 1, and HS ILAE type 2 cases. Reconstructions are shown in coronal, axial, and sagittal orientations, providing a comprehensive visualization of predicted histological patterns throughout the hippocampus. These views facilitated assessment of regional variations, particularly within the granule cell layer and CA1. In addition, **Supplementary Video 1** illustrates the spatial continuity of the predictions across the entire specimen in the coronal plane for all cases. Consistent with the single slice results, cell area predictions showed good agreement with the expected tissue architecture and closely resembled the corresponding histological patterns. Cell density predictions were less accurate overall; however, they revealed distinct differences between no-HS and sclerotic hippocampi. In particular, no-HS specimens exhibited higher predicted cell density throughout the granule cell layer, together with greater contrast between regions of high and low cellular density. In contrast, both HS ILAE type 1 and HS ILAE type 2 cases displayed generally lower density values and reduced spatial heterogeneity across hippocampal subregions.

**Figure 6.**
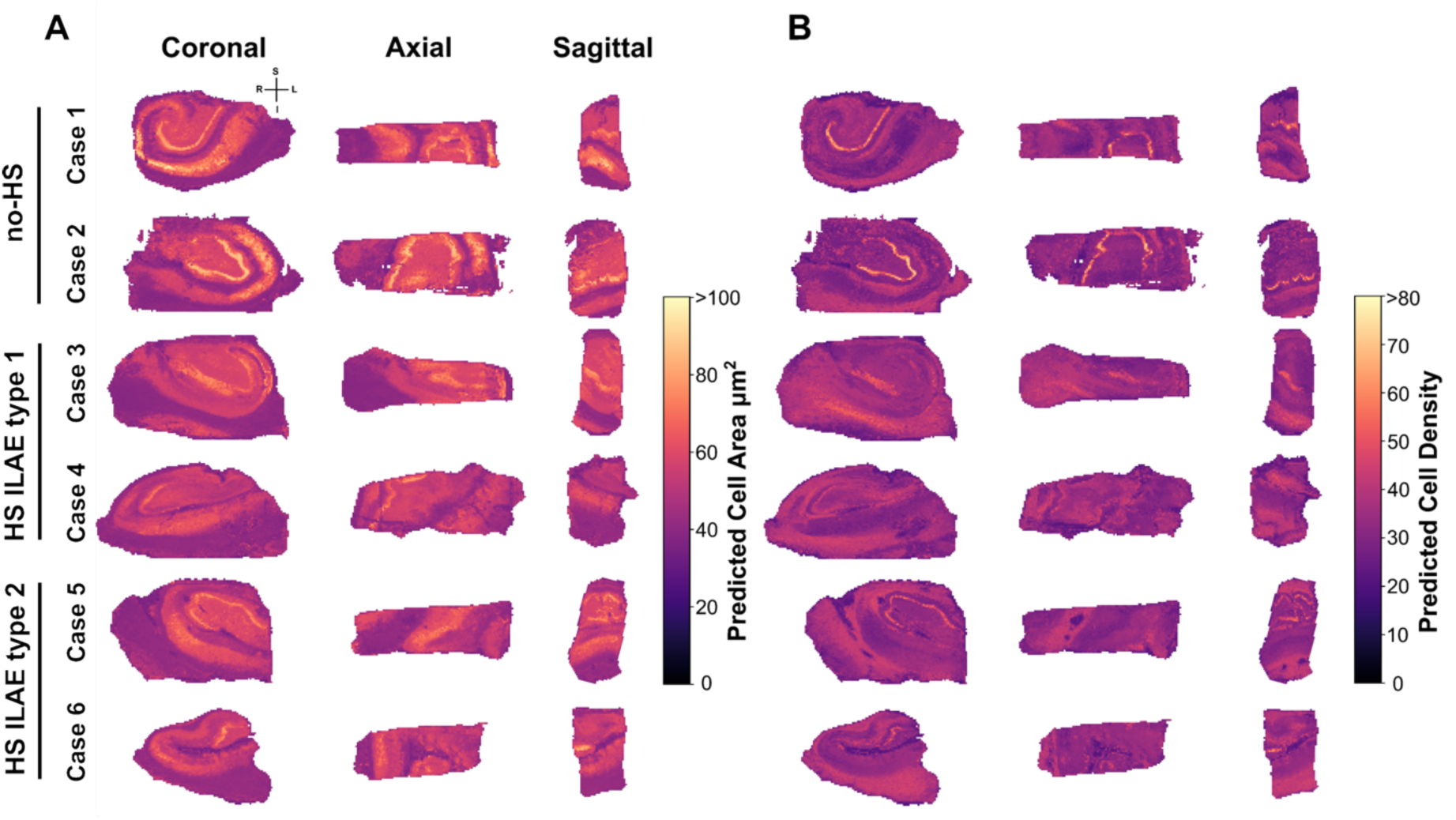
Prediction of cell area and density applying *ω*MDR bin-resolved model on the entire 3D MRI volume. Predicted 3D cell area **(A)** and cell density **(B)** using the *ω*MDR bin-resolved model for all the no-HS and HS ILAE type 1 and 2 cases. The hippocampus visualization is displayed in the coronal, axial and sagittal views.

To further evaluate the spatial variability, the granule cell layer was segmented throughout each 3D predicted cell area and cell density reconstructions (**Fig. 7**). This analysis enabled visualization of both intra-subject and inter-subject variation across the longitudinal extent of the hippocampus. **Fig. 7A** shows the granule cell layer of two Nissl-stained sections of the no-HS case 1 denoting the cellular organization and morphology throughout the region. A similar trend was evident in the corresponding MRI-matched (**Fig. 7B**), indicating that the predicted values reflected underlying histological variation.

**Figure 7.**
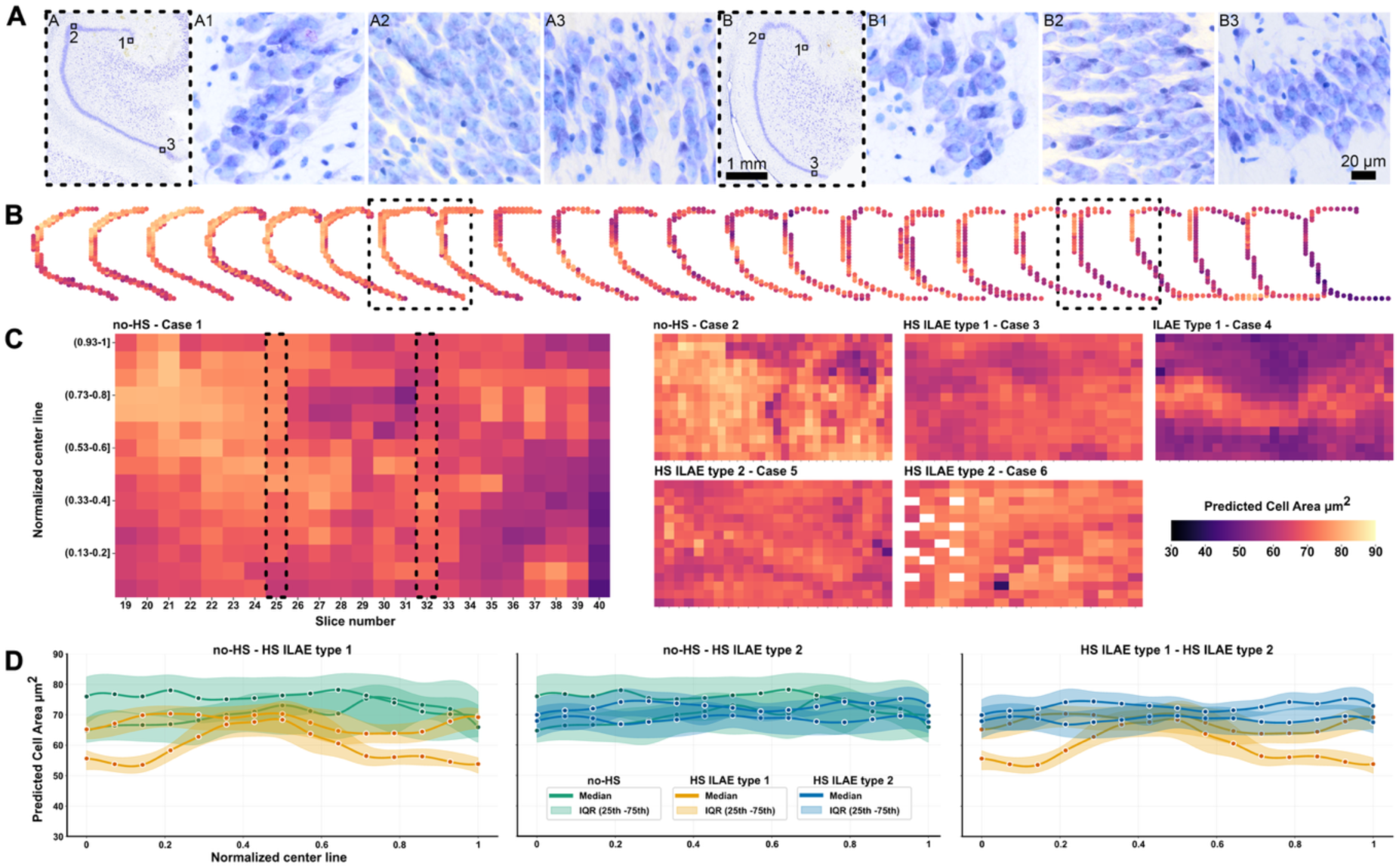
Cell area across 3D predicted slices of the granule cell layer from all subjects. **(A**) Representative photomicrographs of two selected Nissl-stained sections containing granule cell layer from non-HS case 1. Dashed line boxes indicate corresponding MRI-derived granule cel layer in panel B. Locations of higher magnification photomicrographs are marked (1-3) in lower magnification photomicrographs. Note heterogeneity in cell area and density within each granule cell layer. (**B**) Cell area variation of the segmented granule cell layer across all predicted slices. (**C**) Heatmaps from the binned normalized centre line of cell area variation along the granule cell layer for all subjects. (**D**) Median and IQR of the cell area variation across the binned normalized centre line comparing the no-HS cases with HS ILAE type 1, no-HS with HS ILAE type 2, and HS ILAE type 1 with HS ILAE type 2.

Because the hippocampal specimens differed in length, shape, and curvature of the granule cell layer, segmentations were unfolded and spatially normalized to a common two-dimensional representation to facilitate cross-subject comparisons (**Fig. 7C**). This analysis revealed marked variability both within individual hippocampi and across subjects. Notably, HS ILAE type 1 case 4 exhibited the lowest overall cell area values across the analyzed tissue. To quantify group differences, the median and interquartile range (IQR) distributions were compared between no-HS and HS ILAE type 1, HS ILAE type 1 and HS ILAE type 2, and no-HS and HS ILAE type 2 specimens for predicted cell area (**Fig. 7D**). This representation corroborated the finding that no-HS cases can be clearly differentiated from HS ILAE type 1 cases along the hippocampus. Furthermore, the IQRs of the no-HS cases are wider, whereas those of HS ILAE types 1 and 2 are narrower. In this regard, the median values of no-HS and HS ILAE type 2 cases are similar; however, the greater variability observed in no-HS cases appears to be relevant for their distinction.

## Discussion

In this study, we evaluated and predicted histological features of the human hippocampus in MTLE-HS using *ω*MDR-MRI data through a non-linear regression modelling approach based on random forests (RF). We found that cell area was a more accurately predicted histological feature across all cases when using the *ω*MDR-MRI bin-resolved model compared with conventional MRI. This was enabled by the rich acquisition space and quantitative parameters derived from *ω*MDR-MRI, which provide comprehensive microstructural information and support the broader concept of MRI as a tool for non-invasive histological assessment. The 3D predictions revealed spatial variability in histopathology changes, demonstrating the potential of *ω*MDR-MRI to capture tissue heterogeneity throughout the hippocampus in MTLE-HS.

### *ω*MDR-based predictions of histological features

A comprehensive review of diffusion MRI in the hippocampus^35^ highlighted both the advantages and limitations of conventional diffusion MRI for characterizing such a complex structure, emphasizing the need for advanced biophysical modelling approaches and/or acquisitions that can access shorter diffusion times. Importantly, the rate of change of the apparent diffusion coefficient (ADC) with diffusion-encoding frequency has been proposed as a promising measure of hippocampal microstructure.^9,36,37^ In this context, *ω*MDR-MRI integrates this frequency-dependent diffusion approach together with b-tensor shapes, and relaxation to increase the specificity to heterogeneous tissue microstructure.^10,21,26,38^ By integrating these dimensions within a common framework, *ω*MDR-MRI has the potential to increase sensitivity to cellular morphology and organization and, consequently, provide a more comprehensive characterization of hippocampal microstructure.

Recent studies using multidimensional MRI successfully detects astrogliosis and diffuse axonal injury, illustrating the ability of diffusion-relaxation measurements to capture disease-specific microstructural signatures.^39,40^ Likewise, a recent study of ischemic stroke using frequency-dependent diffusion tensor distribution (*ω*DTD) imaging, which characterises frequency-dependent diffusion distributions without the additional relaxation dimensions included in *ω*MDR, demonstrated that diffusion measurements acquired across multiple encoding frequencies improved tissue characterization by increasing sensitivity to microstructural heterogeneity beyond that achievable with conventional diffusion MRI.^12^ Our results extend these observations to HS, demonstrating that *ω*MDR-derived features enhance the prediction of quantitative histological measures, suggesting that frequency-dependent diffusion, b-tensor encoding and relaxation capture alterations in cellular morphology and tissue organization associated with neuronal loss and gliosis.

While our study included the prediction of several histological features derived from the Nissl staining, we focused on the features that are commonly used in pathology to distinguish ILAE classification, such as the area of the cell and density. In this context, predicted variations in cell area may help identify changes associated with neuronal loss and inflammation, whereas alterations in cell density can provide insight into the redistribution of cellular populations across hippocampal subfields. In our study, however, cell density was more challenging to predict quantitatively than cell area. This disparity likely reflects fundamental differences in how the tissue properties contribute to the MRI signal. Still, *ω*MDR-MRI signatures captured clear differences between non-sclerotic and sclerotic hippocampi throughout the tissue volume. Our findings suggest that *ω*MDR-MRI has the potential to bridge the gap between regional histological sampling and whole-hippocampus characterization, providing a more comprehensive view of the spatial complexity of MTLE-HS pathology.

Considering this, the explanatory models trained on all data accounted roughly between 26 % and 67 % of the variance in the histological targets, with Raw 352 and Fusion achieving the highest median R² (0.67 and 0.66, respectively). However, the ranking obtained in R² did not coincide with that of the predictive models obtained under LOSO-CV, where Fusion and ωMDR bin-resolved performed best highlighting the distinction between model fit and predictive generalizability. Because R² is computed on the same data it was trained on, it quantifies how well a model reproduces that data rather than how well it predicts new samples. In random forests, in-sample R² tends to be optimistic, as it is inflated when many correlated predictors are available, since additional features increase the flexibility of the ensemble without necessarily adding information that transfers to new subjects.^32,41^ The Raw 352 representation, which retains the full dimensionality of the acquisition, is particularly susceptible to this effect, and its drop in relative performance under cross-validation (median across all targets R^2^=0.617, E[Q^2^]= 0.31 and E[R]=0.58) suggests that part of its apparent advantage reflects subject-specific structure rather than a generalizable mapping between the MRI signal and the histological outcome.

Conversely, the *ω*MDR-derived representations, such as bin-resolved model, reduce the feature space to physically interpretable summaries, and the fact that Fusion, which combines conventional, raw *ω*MDR data, and *ω*MDR-derived features, remains the best model under both criteria indicates that the three sets of features contain non-reduntant and complementary information contributing added predictive value. For this reason, we consider Q² the more informative criterion for model comparison in this work because it estimates the error the model would incur on a specimen it has never seen, which is the quantity of interest if these models are to be applied to new subjects.^12,33,34^ Together, these results suggest that improved predictive performance is not achieved solely through increased feature dimensionality, but rather through the use of complementary predictors more strongly linked to the underlying tissue microstructure.

Finally, the performance of all models depended strongly on the histological target. Size-related descriptors (area, length, maximum and minimum diameter) were recovered consistently, whereas shape descriptors (circularity, solidity) and cell density were poorly predicted by every representation, with density yielding negative Q² values in several cases. This target dependence suggests that the *ω*MDR signal is sensitive primarily to the geometric scale of the underlying microstructure, while the parameters governing shape and packing density fall below its sensitivity at the resolutions considered here.

### Microstructural imaging challenges in HS

According to ILAE, HS can be categorized into four main subtypes (1-3) and no HS.^16^ Although HS is classically defined by neuronal loss and gliosis, also involves layer-specific cell loss, granule cell dispersion, circuit reorganization, and variable patterns of sclerosis across hippocampal subfields and along the longitudinal axis of the hippocampus. ^16,42–45^ These cases pose significant diagnostic because the histopathological alterations underlying MTLE-HS are highly heterogeneous and can remain undetected by conventional MRI. A recent study using machine learning to distinguish HS cases from no-HS cases showed that no-HS cases can be differentiated from ILAE type 1 cases; however, distinguishing between the different subtypes remains a challenge.^46^ The histopathological heterogeneity highlights the need for imaging approaches capable of probing tissue microstructure and revealing pathological changes beyond macroscopic structural abnormalities. Our study highlights that gold-standard histopathological assessment requires three-dimensional visualization to fully capture the heterogeneity of histological alterations across the hippocampus. This spatial heterogeneity may have important implications for diagnostics and treatment of epilepsy, as conventional two-dimensional assessments may not adequately reflect the complex distribution of pathological changes throughout the tissue.

### Whole-volume characterization improves assessment of HS

Routine neuropathological assessment typically relies on a limited number of representative tissue sections from each specimen. While these sections provide detailed cellular information, they sample only a small portion of the hippocampus and may therefore underestimate the spatial complexity of the disease. Recent advances in 3D hippocampal mapping have demonstrated the importance of whole-volume approaches for capturing the complex anatomical and microstructural organization of the hippocampus.^47–50^ Our results demonstrate substantial variability in cellular morphology and density both within individual hippocampal slices and across the rostrocaudal extent of the hippocampus. Such variability was evident even within the same pathological subtype, suggesting that focal sampling may not fully capture the complexity of the disease process. Such findings reinforce the view that hippocampal sclerosis represents a heterogeneous pathological process and suggest that focal histological sampling may not fully capture the extent of tissue remodeling.

Beyond reproducing known patterns of pathology, the volumetric predictions provided information that would be challenging to obtain from conventional histological assessment alone as comprehensive whole-volume histological reconstruction is typically impractical within routine clinical workflows. Rather than focusing on isolated histological snapshots, whole-volume analysis offers new opportunities for improving pathological characterization and refining diagnostic classification. Moreover, the MRI-based nature of the framework allows for the non-invasive monitoring of spatial evolution of tissue changes through the volumetric MRI-derived histological feature predictions.

### Limitations of the study and future directions

Several limitations should be considered when interpreting the present findings. First, the histological analysis was restricted to Nissl-derived cellular features, whereas additional stains targeting specific pathological processes, such as astrocytosis, microglial activation, myelin content, synaptic remodeling, and neuronal subpopulations, would provide a more comprehensive characterization of hippocampal pathology and enable evaluation of a broader range of MRI–histology relationships. Second, the study was performed in a relatively small cohort of resected hippocampi and relied on MRI–histology matching of selected tissue sections. While in-plane resolution and appearance between MRI and histology correspond well, it is important to note that the slice thickness between both modalities are considerably different. Future studies should include larger cohorts and leverage complete hippocampal reconstructions to investigate disease-related microstructural patterns along the entire rostrocaudal axis. Such approaches would be particularly relevant in MTLE-HS, where the severity and distribution of sclerosis are known to vary across hippocampal subfields and longitudinal regions, potentially leading to pathological heterogeneity that may not be captured by routine histological sampling. In this context, *ω*MDR-based prediction of histological features across whole resected specimens could provide a valuable framework for guiding pathological assessment, identifying regions of interest for detailed examination, and ultimately supporting diagnosis. Notably, robust prediction performance was achieved despite the limited number of hippocampal specimens, suggesting that the multidimensional diffusion–relaxation signatures encode biologically meaningful information that is strongly linked to histological tissue characteristics.

More broadly, the framework presented here is not restricted to epilepsy and could be extended to other neurological diseases characterized by complex cellular and microstructural remodeling, including neurodegenerative disorders, brain tumors, traumatic brain injury, and inflammatory diseases. Ultimately, combining *ω*MDR, quantitative histopathology, and predictive modelling may enable the development of robust imaging biomarkers that provide histology-like information non-invasively, bringing MRI closer to the longstanding goal of *in vivo* tissue characterization at the cellular scale.

## Acknowledgements

*Ex vivo* MRI is carried out with the support of Kuopio Biomedical Imaging Unit, University of Eastern Finland, Kuopio, Finland (part of Biocenter Kuopio, Finnish Biomedical Imaging Node, and EuroBioImaging). The computational analyzes were performed on servers provided by UEF Bioinformatics Center, University of Eastern Finland, Finland and CSC – IT Center for Science, Finland. We thank Pasi Miettinen, Merja Lukkari and Maarit Pulkkinen for their excellent technical assistance.

## Funding

This work was supported by the Jane and Aatos Erkko Foundation, and the Research Council of Finland (#323385 and #361370 to AS), Flagship of Advanced Mathematics for Sensing Imaging and Modelling (FAME; #358944), and Finnish Cultural Foundation (#65242131 to ON).

## Competing interests

The authors report no competing interests.

## Notes

### Competing Interest Statement

The authors have declared no competing interest.

### Author Declarations

The Ethics Committee of Kuopio University Hospital has approved the study for patients in 2015 (128/2015, 21.4.2015). The tenets of the Declaration of Helsinki are followed. We have also updated the consents and patient information in 2018-2019 according to the European Union General Data Protection Regulation. Each patient or a legal guardian provided written informed consent to study procedures before any procedure was performed. Patient information was pseudonymized, and only the patient code was used for identification.

